# The association between antidepressant prescribing and mortality in older adults in English primary care

**DOI:** 10.64898/2026.12.13.26369565

**Authors:** Anna Witcombe, Joseph F Hayes, David Osborn, Annie Jeffery

## Abstract

**Aim:** To investigate the association between antidepressant treatment and mortality (all-cause and cause specific: cardiovascular, cancer, endocrine, respiratory and unnatural), in older adults with depression.

**Methods:** Nested case-control study using primary care data from the UK’s Clinical Practice Research Datalink. Cases were defined as individuals with a recorded date of death, controls were individuals who did not yet have a recorded date of death. We used conditional logistic regression to estimate incident rate ratios (IRR) and the 95% confidence intervals (CI) for the association between antidepressant prescribing and mortality. We adjusted for demographic characteristics, comorbidities, health service and previous medication use.

**Results:** We included 63,878 adults aged 65+ with depression. We identified 12,869 cases with a recorded date of death, and 51,009 controls. We found an increase in all-cause mortality (IRR 1.17, 95% CI 1.11-1.24) in those who were prescribed antidepressants, compared to those not prescribed antidepressants. We found a decrease in rates of the following cause-specific mortality: unnatural (IRR 0.48, 95% CI 0.32-0.72), respiratory (IRR 0.72, 95% CI 0.61-0.86), and cancer (IRR 0.83, 95% CI 0.75-0.93). We found no evidence of a difference for endocrine (IRR 1.67, 95% CI 0.92-3.04) or cardiovascular related causes of mortality (IRR 0.98, 95% CI 0.88-1.10). We found no differences according to the cumulative duration of antidepressant treatment or according to the number of antidepressant agents prescribed, indicating that these findings were unlikely to be causal.

**Conclusions:** The association between antidepressant prescribing and mortality in older adults differs markedly by cause. Successful treatment of depression with antidepressants may reduce the risk of mortality from some causes. We suspect the observed increase in all-cause mortality is driven by increased antidepressant prescribing in people with dementia (the most common cause of mortality in older adults) and not a causal effect of antidepressant medication itself.

## INTRODUCTION

Depression is estimated to affect 28.4% of older adults globally,^1^ within whom it is associated with an increased risk of self-neglect,^2^ somatic multimorbidity,^3^ frailty,^4^ and mortality.^5^ Thus, the administration of effective treatment for depression in this group is crucial. Antidepressant medications are recommended to treat moderate-to-severe depression.^6^ However, these medications can cause side effects that may be particularly harmful in older adults including: cardiovascular symptoms, dizziness, gastrointestinal bleeding or disturbances, changes in appetite, and hyponatraemia.^7^ And older adults have an increased risk of experiencing side effects of antidepressant treatment^8^. Decisions to prescribe antidepressants must therefore balance an increased need for treatment with an increased risk of harm.

Previous studies have investigated the effect of antidepressant treatment on all-cause mortality in older adults. One UK-based cohort study found an increased risk of all-cause mortality in older adults with depression who were prescribed antidepressants compared to their counterparts who were not prescribed antidepressants.^9^ An Australian-based cohort study found no association between antidepressants and all-cause mortality in older males with depression.^10^ Neither study explored differences according to specific mortality causes. We are aware of one study in older adults which found a decreased risk of suicide in older adults taking antidepressants.^11^ However, we are aware of no studies distinguishing between somatic causes. While it is possible that antidepressants reduce the risk of mortality across all causes, by reducing the negative impact of depression on overall physical health, risk of suicide and accidental injury, failure to separate mortality causes may result in elevated risk from one cause of mortality obscuring reduced risk from another and vice versa. Therefore, it is important to understand whether differences in mortality risk are universal across different causes. ^11^

We used English primary care data to perform nested-case control study in adults aged 65+ with depression, investigating the association between antidepressant treatment and i) all-cause mortality, ii) cause-specific mortality (cardiovascular, cancer, endocrine, respiratory, and unnatural deaths). First, we investigated the association between having any antidepressant prescription and our mortality outcomes. We hypothesised that antidepressant prescribing would be associated with a reduced risk of all-cause and each cause-specific mortality. This is based on the assumption that successful depression treatment would consequently improve physical health and reduce suicide and accidental injury. Second, we investigated the association between the cumulative duration of antidepressant treatment and our mortality outcomes. We hypothesised there would be no harmful dose-response effect of antidepressant treatment, as this would be outweighed by the beneficial effects of successfully treating depression. Third, we investigated the association between the number of different antidepressant agents prescribed (indicating difficult to treat depression) and our mortality outcomes. We hypothesised that being prescribed three or more different antidepressant agents would be associated with the smallest reduction in mortality rates across all causes, as this is indicative of depression being more difficult-to-treat.

## METHODS

### Design and setting

We performed a nested case-control study using nationally-representative longitudinal data from the UK Clinical Practice Research Datalink (CPRD).^12^ We chose the nested case-control design for two reasons. Firstly, it has the same benefits as a cohort study in selecting controls (described below) at the same time point as cases and from the same at-risk source population, thereby minimising selection bias typically found in traditional case-control studies.^13^ Secondly, it is advantageous at assessing time-varying exposures, as the exposure can occur at any point during the observed period.^13^

This study replicates the design of a previous studies investigating the effects of antidepressants on mortality in people with type 2 diabetes using CPRD data^14^ and is illustrated in Figure 1.

**Figure 1.**
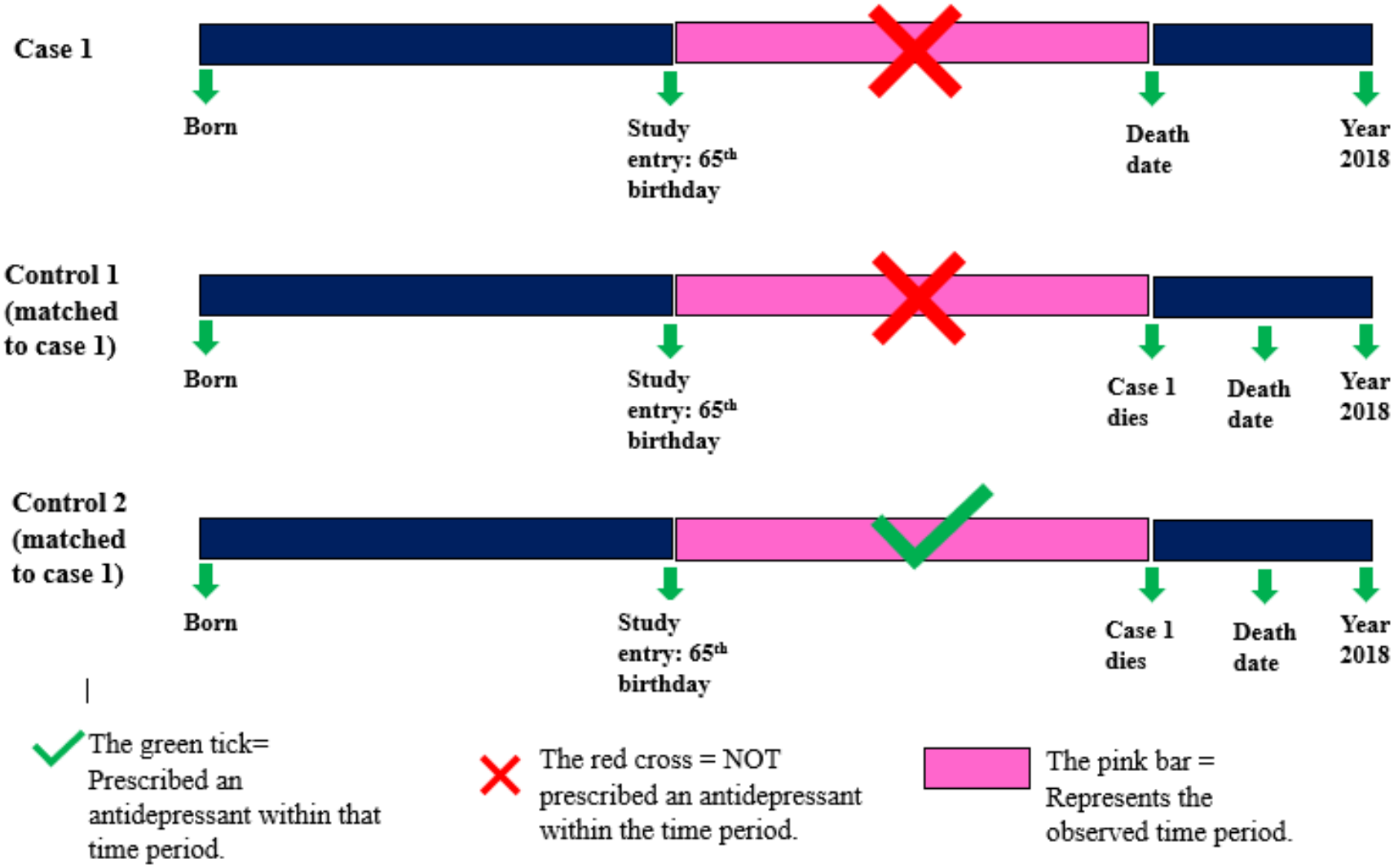
Graphical representation of the nested case-control design: Example timelines of cases (those with recorded death date) and controls (those without recorded death date) during which the exposure to an antidepressant prescription was evaluated

The CPRD is an electronic health record (EHR) dataset encompassing anonymised primary care records for 60 million patients. Patients included in CPRD are representative of the UK population in terms of age, sex, geography, and ethnicity.^15,16^ The CPRD has an average of 13-years of follow-up per patient and collects information on demographic characteristics, diagnosis and symptoms, prescriptions, tests, and referrals. The CPRD includes two separate datasets, Gold and Aurum (based on the EHR software provider), which were combined for the current study. Both CPRD Gold and Aurum are linked to death registration data from consenting practices within England, from the Office of National Statistics (ONS). We included only practices with linked ONS data, as only these had causes of mortality available.

### Ethical approval

CPRD obtains ethical approval from the Health Research Authority, which supports research utilising anonymised patient data. For the current study, approval to use CPRD data was obtained as part of a wider research project; and was approved by the independent scientific advisory committee at the clinical practice research datalink (CPRD) (protocol number: 21_001648).

### Participants

We included adults aged 65 years and over with depression recorded after their 65^th^ birthday and during the study observation period. We included individuals regardless of their previous history of depression. We identified depression by having a record of depression symptoms, diagnosis, or processes of care (e.g. depression monitoring letter).

The study period ran from the 1^st^ of January 2000 until the 31^st^ of December 2018. We censored participants at their date of death (cases) or the end of the observation period (controls).

### Identifying cases: Individuals who had a recorded date of death

We specified individuals with a date of death recorded during the study period, after their 65^th^ birthday, whilst registered at a CPRD practice. We calculated the observation period as the number of days between their 65^th^ birthday (study entry) and date of death (outcome date). We excluded cases who could not be matched to one or more suitable controls.

### Identifying controls: Individuals who remained alive

We included all older adults who met our patient inclusion criteria as potential controls, regardless of whether or not they later became a case. We randomly matched between one and four controls to each case based on sex; GP practice; and having at least as many days follow-up time, with a record of depression during this time.

For controls, we determined the outcome date on the same number if days after study entry, as their respective case’s observation period.

### Outcomes

Our outcome was mortality, measured by a recorded date of death. We initially investigated all-cause mortality, then performed sub-group analyses according to cause-specific mortality (endocrine, cardiovascular, cancer, respiratory, and unnatural (including suicide)). We used linked ONS data to identify the primary cause of death for each case. Controls were assigned into the same cause-specific mortality subgroup as their matched case.

### Exposures

We defined our primary exposure variable as being prescribed one or more antidepressants between the study entry date (65^th^ birthday) and the outcome date. We included antidepressant medications which were licensed for treating depression in the UK during the study period (see Supplementary File A).

We performed secondary analyses on two subcategories of the primary exposure.

Firstly, the cumulative duration of antidepressant treatment. We calculated this as the number of days between the first and last prescription of any antidepressant, plus the duration of the last prescription. If the individual had a gap of more than 60 days following the expected end date of the previous prescription with no additional antidepressant prescription recorded, we considered that to be the last prescription in that treatment episode. We included any subsequent prescriptions in the total cumulative duration but were considered as a new treatment episode. Cumulative duration of antidepressant treatment was categorised into four groups: <6 months, 6-12 months, 13-24 months, and >24 months.

Secondly, the number of different antidepressant agents prescribed during the observation period, indicative of difficult-to-treat depression. We categorised this into four groups, 0 was the reference category, and then 1,2,3+.

The reference category of for each exposure was no antidepressant prescription during the observed period.

### Confounder adjustment

Full information on confounders is included in Supplementary File B. In brief, we included confounders which we considered to potentially influence the relationship between the exposure (antidepressant prescribing) and the outcome (mortality).

We included the following health characteristics associated with antidepressant use (either directly or indirectly through an association with depression) and mortality (either directly or indirectly through an association with poor overall physical health, or health behaviours): smoking, individual comorbidities, and medication history (antidepressant medication in last 12 months, any other medication in last 90 days).

We included the following demographic characteristics: sex, ethnicity and GP practice. We grouped ethnicity as White, Asian, Black, Mixed, Other. We recoded ethnicity as “White” if information regarding ethnicity was missing. The CPRD population has been found to be representative of the UK population in terms of ethnicity,^16,17^ given this over 93% of individuals with missing ethnicity would be expected to be of white ethnicity. This approach is in line with other research studies utilising the CPRD dataset.^14^ We did not include age as all participants were 65 years old at study entry. We did not have individual patient-level data on deprivation, however, this will have partially accounted for by matching on GP practice, based on the assumption that people attending the same GP practice are more likely to live in an area with a similar level of deprivation.

### Statistical analyses

We used conditional logistic regressions to the association between antidepressant prescribing and mortality, accounting for the fact that cases had been individually matched to controls. As part of the nested case-control design we utilised incidence density sampling, thereby enabling us to calculate incident rate ratios (IRRs) from the odds ratio’s given by the conditional logistic regression, with little or no loss of accuracy.^13^ We initially performed univariable analysis, followed by multivariable analysis which adjusted for all the previously outlined confounding variables. We used StataMP version 17 for all analysis.

## RESULTS

Our study was nested in a cohort of 63,878 older adults with depression aged 65 years old, who were either prescribed or not prescribed an antidepressant medication during their EHR follow-up and were eligible for ONS mortality data linkage. From this cohort, we identified 12,869 cases who had a recorded date and cause of death, and 51,009 controls, who were presumed still alive at the date of death of their matched case. We observed adults included within the study for a median of 8.21 years (IQR 4.89-11.77).

Of the 12,869 cases who died, 4,363 died from cancer, 2,899 died from cardiovascular causes, 193 died from endocrine causes, 1,857 died from respiratory causes, and 305 died from unnatural causes (including suicide). A break down of the individual conditions included in each mortality-cause group is included in Supplementary File C.

Cases and controls were relatively balanced in relation to baseline characteristics, with the exception of cases having higher rates of most comorbidities (Table 1). Older adults with an antidepressant prescription and those without an antidepressant prescription were also relatively balanced in relation to baseline characteristics (Table 2).

**Table 1:**
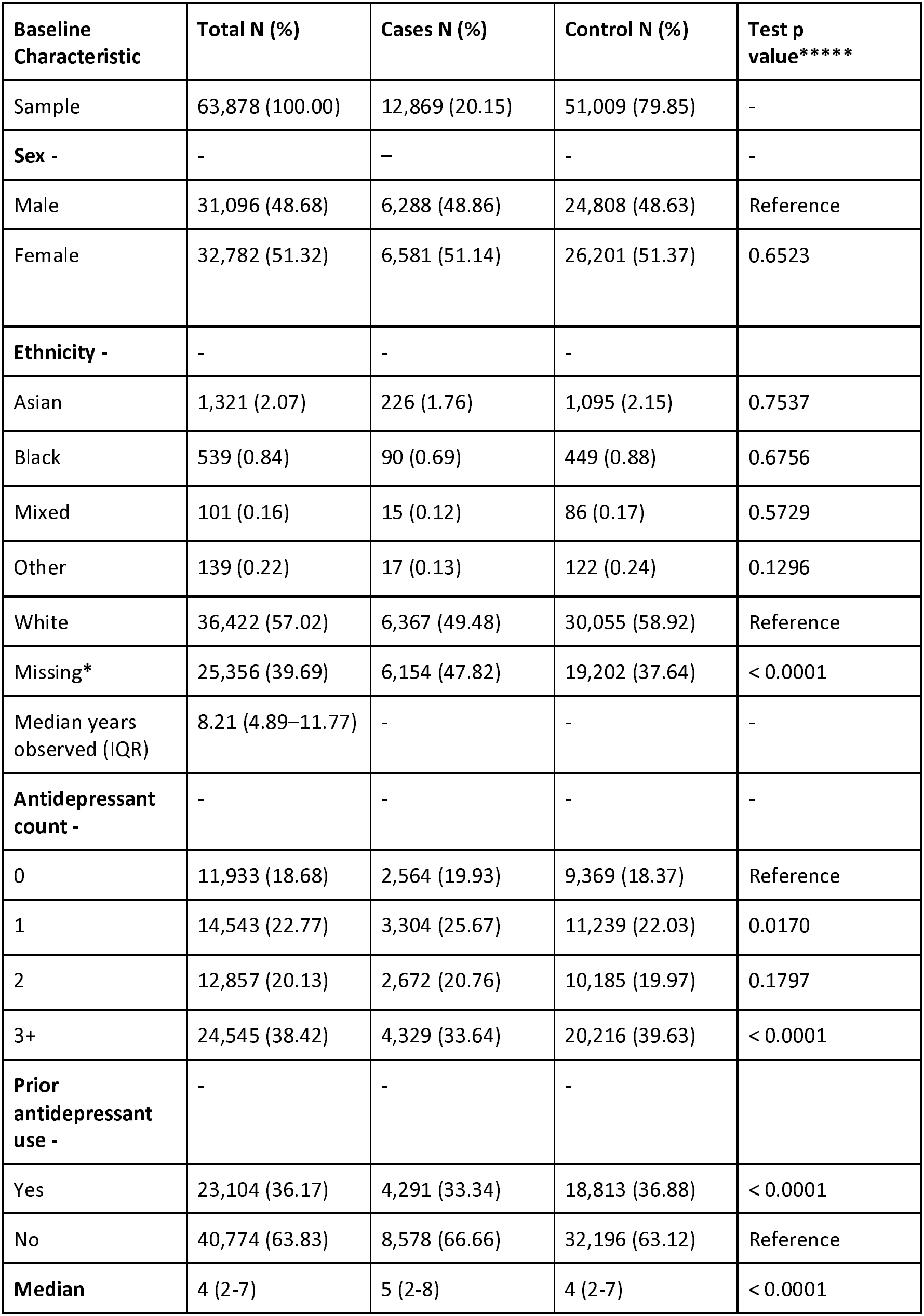
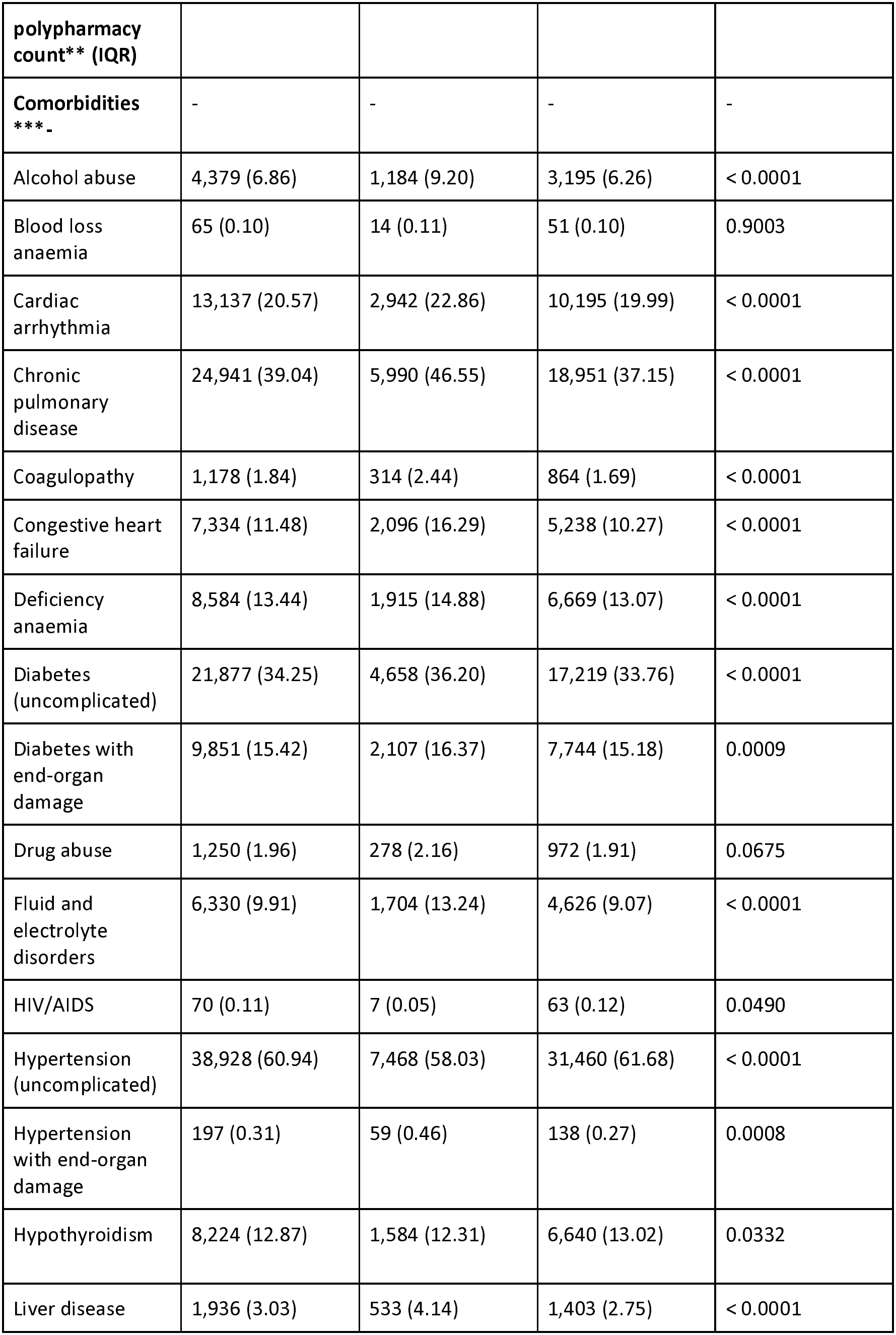
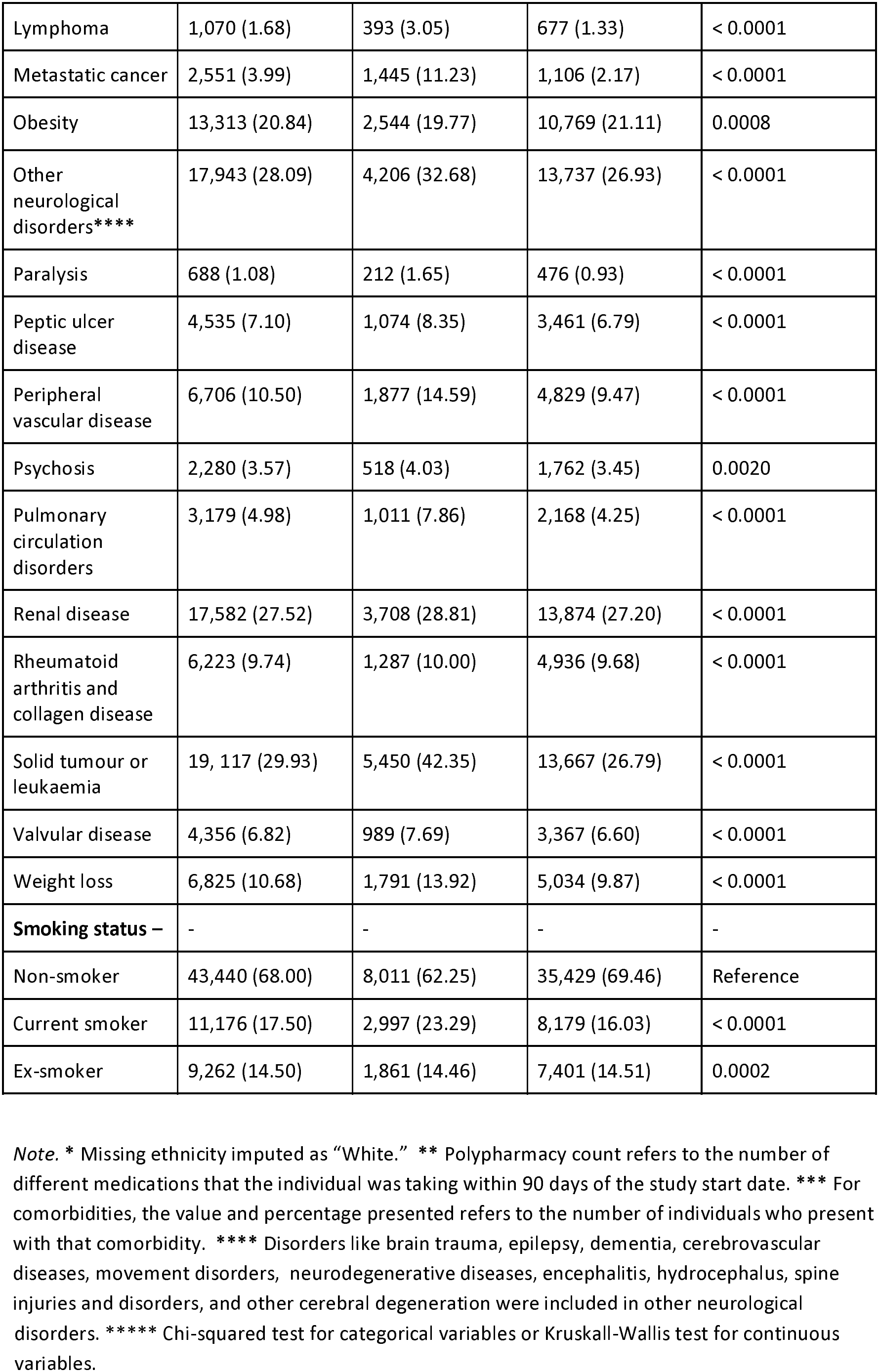
The baseline characteristics of older adults included within the study.

| **Baseline Characteristic** | **Total N (%)** | **Cases N (%)** | **Control N (%)** | **Test p value\*\*\*\*\*** |
|---|---|---|---|---|
| Sample | 63,878 (100.00) | 12,869 (20.15) | 51,009 (79.85) | - |
| **Sex -** | - | – | - | - |
| Male | 31,096 (48.68) | 6,288 (48.86) | 24,808 (48.63) | Reference |
| Female | 32,782 (51.32) | 6,581 (51.14) | 26,201 (51.37) | 0.6523 |
| **Ethnicity -** | - | - | - |  |
| Asian | 1,321 (2.07) | 226 (1.76) | 1,095 (2.15) | 0.7537 |
| Black | 539 (0.84) | 90 (0.69) | 449 (0.88) | 0.6756 |
| Mixed | 101 (0.16) | 15 (0.12) | 86 (0.17) | 0.5729 |
| Other | 139 (0.22) | 17 (0.13) | 122 (0.24) | 0.1296 |
| White | 36,422 (57.02) | 6,367 (49.48) | 30,055 (58.92) | Reference |
| Missing* | 25,356 (39.69) | 6,154 (47.82) | 19,202 (37.64) | < 0.0001 |
| Median years observed (IQR) | 8.21 (4.89–11.77) | - | - | - |
| **Antidepressant count -** | - | - | - | - |
| 0 | 11,933 (18.68) | 2,564 (19.93) | 9,369 (18.37) | Reference |
| 1 | 14,543 (22.77) | 3,304 (25.67) | 11,239 (22.03) | 0.0170 |
| 2 | 12,857 (20.13) | 2,672 (20.76) | 10,185 (19.97) | 0.1797 |
| 3+ | 24,545 (38.42) | 4,329 (33.64) | 20,216 (39.63) | < 0.0001 |
| **Prior antidepressant use -** | - | - | - |  |
| Yes | 23,104 (36.17) | 4,291 (33.34) | 18,813 (36.88) | < 0.0001 |
| No | 40,774 (63.83) | 8,578 (66.66) | 32,196 (63.12) | Reference |
| **Median** | 4 (2-7) | 5 (2-8) | 4 (2-7) | < 0.0001 |
| **polypharmacy count\*\* (IQR)** |  |  |  |  |
| **Comorbidities \*\*\*-** | - | - | - | - |
| Alcohol abuse | 4,379 (6.86) | 1,184 (9.20) | 3,195 (6.26) | < 0.0001 |
| Blood loss anaemia | 65 (0.10) | 14 (0.11) | 51 (0.10) | 0.9003 |
| Cardiac arrhythmia | 13,137 (20.57) | 2,942 (22.86) | 10,195 (19.99) | < 0.0001 |
| Chronic pulmonary disease | 24,941 (39.04) | 5,990 (46.55) | 18,951 (37.15) | < 0.0001 |
| Coagulopathy | 1,178 (1.84) | 314 (2.44) | 864 (1.69) | < 0.0001 |
| Congestive heart failure | 7,334 (11.48) | 2,096 (16.29) | 5,238 (10.27) | < 0.0001 |
| Deficiency anaemia | 8,584 (13.44) | 1,915 (14.88) | 6,669 (13.07) | < 0.0001 |
| Diabetes (uncomplicated) | 21,877 (34.25) | 4,658 (36.20) | 17,219 (33.76) | < 0.0001 |
| Diabetes with end-organ damage | 9,851 (15.42) | 2,107 (16.37) | 7,744 (15.18) | 0.0009 |
| Drug abuse | 1,250 (1.96) | 278 (2.16) | 972 (1.91) | 0.0675 |
| Fluid and electrolyte disorders | 6,330 (9.91) | 1,704 (13.24) | 4,626 (9.07) | < 0.0001 |
| HIV/AIDS | 70 (0.11) | 7 (0.05) | 63 (0.12) | 0.0490 |
| Hypertension (uncomplicated) | 38,928 (60.94) | 7,468 (58.03) | 31,460 (61.68) | < 0.0001 |
| Hypertension with end-organ damage | 197 (0.31) | 59 (0.46) | 138 (0.27) | 0.0008 |
| Hypothyroidism | 8,224 (12.87) | 1,584 (12.31) | 6,640 (13.02) | 0.0332 |
| Liver disease | 1,936 (3.03) | 533 (4.14) | 1,403 (2.75) | < 0.0001 |
| Lymphoma | 1,070 (1.68) | 393 (3.05) | 677 (1.33) | < 0.0001 |
| Metastatic cancer | 2,551 (3.99) | 1,445 (11.23) | 1,106 (2.17) | < 0.0001 |
| Obesity | 13,313 (20.84) | 2,544 (19.77) | 10,769 (21.11) | 0.0008 |
| Other neurological disorders**** | 17,943 (28.09) | 4,206 (32.68) | 13,737 (26.93) | < 0.0001 |
| Paralysis | 688 (1.08) | 212 (1.65) | 476 (0.93) | < 0.0001 |
| Peptic ulcer disease | 4,535 (7.10) | 1,074 (8.35) | 3,461 (6.79) | < 0.0001 |
| Peripheral vascular disease | 6,706 (10.50) | 1,877 (14.59) | 4,829 (9.47) | < 0.0001 |
| Psychosis | 2,280 (3.57) | 518 (4.03) | 1,762 (3.45) | 0.0020 |
| Pulmonary circulation disorders | 3,179 (4.98) | 1,011 (7.86) | 2,168 (4.25) | < 0.0001 |
| Renal disease | 17,582 (27.52) | 3,708 (28.81) | 13,874 (27.20) | < 0.0001 |
| Rheumatoid arthritis and collagen disease | 6,223 (9.74) | 1,287 (10.00) | 4,936 (9.68) | < 0.0001 |
| Solid tumour or leukaemia | 19, 117 (29.93) | 5,450 (42.35) | 13,667 (26.79) | < 0.0001 |
| Valvular disease | 4,356 (6.82) | 989 (7.69) | 3,367 (6.60) | < 0.0001 |
| Weight loss | 6,825 (10.68) | 1,791 (13.92) | 5,034 (9.87) | < 0.0001 |
| **Smoking status –** | - | - | - | - |
| Non-smoker | 43,440 (68.00) | 8,011 (62.25) | 35,429 (69.46) | Reference |
| Current smoker | 11,176 (17.50) | 2,997 (23.29) | 8,179 (16.03) | < 0.0001 |
| Ex-smoker | 9,262 (14.50) | 1,861 (14.46) | 7,401 (14.51) | 0.0002 |

*Note.* \* Missing ethnicity imputed as “White.” \*\* Polypharmacy count refers to the number of different medications that the individual was taking within 90 days of the study start date. \*\*\* For comorbidities, the value and percentage presented refers to the number of individuals who present with that comorbidity. \*\*\*\* Disorders like brain trauma, epilepsy, dementia, cerebrovascular diseases, movement disorders, neurodegenerative diseases, encephalitis, hydrocephalus, spine injuries and disorders, and other cerebral degeneration were included in other neurological disorders. \*\*\*\*\* Chi-squared test for categorical variables or Kruskall-Wallis test for continuous variables.

**Table 2:** The baseline characteristics of the older adults with an antidepressant prescription and those without an antidepressant prescription.

| **Baseline Characteristic** | **Total N (%)** | **Antidepressant prescription N (%)** | **No antidepressant prescription N (%)** | **Test p value\*\*\*\*** |
|---|---|---|---|---|
| Sample size | 63,878 (100) | 51,945 (81.32) | 11,933 (18.68) | - |
| **Sex -** | - | - | - | - |
| Male | 31,096 (48.68) | 24,001 (46.20) | 7,095 (59.46) | Reference |
| Female | 32,782 (51.32) | 27,944 (53.80) | 4,838 (40.54) | <0.0001 |
| **Ethnicity –** | - | - | - | - |
| Asian | 1,321 (2.07) | 841 (1.62) | 480 (4.02) | <0.0001 |
| Black | 539 (0.84) | 321 (0.62) | 218 (1.83) | <0.0001 |
| Mixed | 101 (0.16) | 69 (0.13) | 32 (0.27) | 0.0002 |
| Other | 139 (0.22) | 108 (0.21) | 31 (0.26) | 0.2018 |
| White | 36,422 (57.02) | 29,877 (57.52) | 6,545 (54.85) | Reference |
| Missing | 25,356 (39.69) | 20,729 (39.90) | 4,627 (38.77) | <0.0001 |
| Median years observed (IQR) | 8.18 (4.88–11.71) | 8.18 (4.88-11.71) | 8.21 (4.84-11.73) | 0.4385 |
| **Median polypharmacy count\* (IQR)** | 4 (2-7) | 4 (2-6) | 3 (1-5) | < 0.0001 |
| **Comorbidities\*\* –** | - | - | - | - |
| Alcohol abuse | 4,379 (6.86) | 3,725 (7.17) | 654 (5.48) | < 0.0001 |
| Blood loss anaemia | 65 (0.10) | 55 (0.11) | 10 (0.08) | 0.601 |
| Cardiac arrhythmia | 13,137 (20.57) | 10,410 (20.04) | 2,727 (22.85) | < 0.0001 |
| Chronic pulmonary disease | 24,941 (39.04) | 20,782 (40.00) | 4,159 (34.85) | < 0.0001 |
| Coagulopathy | 1,178 (1.84) | 935 (1.80) | 243 (2.04) | 0.0904 |
| Congestive heart failure | 7,334 (11.48) | 5,792 (11.15) | 1,542 (12.92) | < 0.0001 |
| Deficiency anaemia | 8,584 (13.44) | 7,247 (13.95) | 1,337 (11.20) | < 0.0001 |
| Diabetes (uncomplicated) | 21,877 (34.25) | 17,073 (32.87) | 4,804 (40.26) | < 0.0001 |
| Diabetes with end-organ damage | 9,851 (15.42) | 7,543 (14.52) | 2,308 (19.34) | < 0.0001 |
| Drug abuse | 1,250 (1.96) | 1,129 (2.17) | 121 (1.01) | < 0.0001 |
| Fluid and electrolyte disorders | 6,330 (9.91) | 5,258 (10.12) | 1,072 (8.98) | 0.0002 |
| HIV/AIDS | 70 (0.11) | 54 (0.10) | 16 (0.13) | 0.4571 |
| Hypertension (uncomplicated) | 38,928 (60.94) | 31,417 (60.48) | 7,511 (62.94) | < 0.0001 |
| Hypertension with end-organ damage | 197 (0.31) | 140 (0.27) | 57 (0.48) | 0.0003 |
| Hypothyroidism | 8,224 (12.87) | 6,929 (13.33) | 1,295 (10.85) | < 0.0001 |
| Liver disease | 1,936 (3.03) | 1,572 (3.03) | 364 (3.05) | 0.9134 |
| Lymphoma | 1,070 (1.68) | 882 (1.70) | 188 (1.58) | 0.3678 |
| Metastatic cancer | 2,551 (3.99) | 2,077 (4.00) | 474 (3.97) | 0.9153 |
| Obesity | 13,313 (20.84) | 10,870 (20.93) | 2,443 (20.47) | 0.277 |
| Other neurological disorders**\*\*\*** | 17,943 (28.09) | 15,044 (28.96) | 2,899 (24.29) | < 0.0001 |
| Paralysis | 688 (1.08) | 588 (1.13) | 100 (0.84) | 0.0058 |
| Peptic ulcer disease | 4,535 (7.10) | 3,770 (7.26) | 765 (6.41) | 0.0012 |
| Peripheral vascular disease | 6,706 (10.50) | 5,394 (10.38) | 1,312 (10.99) | 0.0517 |
| Psychosis | 2,280 (3.57) | 1,948 (3.75) | 332 (2.78) | < 0.0001 |
| Pulmonary circulation disorders | 3,179 (4.98) | 2,672 (5.14) | 507 (4.25) | < 0.0001 |
| Renal disease | 17,582 (27.52) | 14,384 (27.69) | 3,198 (26.80) | 0.0507 |
| Rheumatoid arthritis and collagen disease | 6,223 (9.74) | 5,301 (10.21) | 922 (7.73) | < 0.0001 |
| Solid tumour or leukaemia | 19, 117 (29.93) | 15,537 (29.91) | 3,580 (30.00) | 0.8546 |
| Valvular disease | 4,356 (6.82) | 3,455 (6.65) | 901 (7.55) | 0.0005 |
| Weight loss | 6,825 (10.68) | 5,909 (11.38) | 916 (7.68) | < 0.0001 |
| **Smoking status –** | - | - | - |  |
| Non-smoker | 43,440 (68.00) | 35,416 (68.18) | 8,024 (67.24) | Reference |
| Current smoker | 11,176 (17.50) | 9,134 (17.58) | 2,042 (17.11) | < 0.0001 |
| Ex-smoker | 9,262 (14.50) | 7,395 (14.24) | 1,867 (15.65) | < 0.0001 |

*Note.* Antidepressant prescription includes individuals with 1,2,3+ antidepressant prescriptions. \* Polypharmacy count refers to the number of different medications that the individual was taking within 90 days of the study start date. \*\* For comorbidities, the value and percentage presented refers to the number of individuals who present with that comorbidity. **\*\*\*** Disorders like brain trauma, epilepsy, dementia, cerebrovascular diseases, movement disorders, neurodegenerative diseases, encephalitis, hydrocephalus, spine injuries and disorders, and other cerebral degeneration were included in other neurological disorders. \*\*\*\* Chi-squared test for categorical variables or Kruskall-Wallis test for continuous variables.

After adjustment for confounders, we found that older adults with depression who were prescribed an antidepressant, had higher rates of all-cause mortality compared to those adults with depression who were not prescribed an antidepressant (adjusted IRR 1.17, 95% CI 1.11-1.24) (Table 3).

**Table 3:** IRR and 95% CI’s for the association between antidepressant prescribing (any antidepressant versus no antidepressant) and mortality cause; for the cumulative duration of antidepressant prescribing and mortality cause; and for the association between the number of different antidepressant agents prescribed and mortality cause.

| **Mortality Cause** | **Cases N (%)** | **Controls N (%)** | **Univariable IRR (95% CI)** | **Multivariable IRR (95% CI)** |
|---|---|---|---|---|
| **All-cause -** | - | - | - | - |
| No antidepressant | 2,655 (20.63) | 11,642 (22.82) | Reference | Reference |
| Any antidepressant | 10,214 (79.37) | 39,367 (77.18) | 1.15 (1.10-1.21) | 1.17 (1.11-1.24) |
| **Endocrine -** | - | - | - | - |
| No antidepressant | 50 (25.91) | 176 (22.86) | Reference | Reference |
| Any antidepressant | 143 (74.09) | 594 (77.14) | 1.21 (0.82-1.77) | 1.67 (0.92-3.04) |
| **Cardiovascular -** | - | - | - | - |
| No antidepressant | 685 (23.63) | 2,712 (23.55) | Reference | Reference |
| Any antidepressant | 2,214 (76.37) | 8,804 (76.45) | 1.00 (0.91-1.11) | 0.98 (0.88-1.10) |
| **Cancer -** | - | - | - | - |
| No antidepressant | 923 (21.16) | 3,937 (22.70) | Reference | Reference |
| Any antidepressant | 3,440 (78.84) | 13,409 (77.30) | 0.90 (0.83-0.98) | 0.83 (0.75-0.93) |
| **Respiratory -** | - | - | - | - |
| No antidepressant | 307 (16.53) | 1,600 (21.71) | Reference | Reference |
| Any antidepressant | 1,550 (83.47) | 5,771 (78.29) | 0.70 (0.61-0.80) | 0.72 (0.61-0.86) |
| **All unnatural -** | - | - | - | - |
| No antidepressant | 39 (12.79) | 259 (21.28) | Reference | Reference |
| Any antidepressant | 266 (87.21) | 958 (78.72) | 0.51 (0.35-0.75) | 0.48 (0.32-0.72) |
| **All cause -** | - | - | - | - |
| No antidepressant | 2,655 (20.63) | 11,642 (22.82) | Reference | Reference |
| 1-6 months | 3,267 (25.39) | 10,894 (21.36) | 1.33 (1.25-1.41) | 1.32 (1.24-1.41) |
| 6-12 months | 1,241 (9.64) | 4,613 (9.04) | 1.20 (1.11-1.30) | 1.17 (1.08-1.27) |
| 13-24 months | 1,396 (10.85) | 5,348 (10.49) | 1.16 (1.08-1.25) | 1.15 (1.06-1.25) |
| 25+ months | 4,310 (33.49) | 18,512 (36.29) | 1.03 (0.97-1.09) | 1.03 (0.97-1.10) |
| **Endocrine -** | - | - | - | - |
| No antidepressant | 50 (25.91) | 176 (22.86) | Reference | Reference |
| 1-6 months | 40 (20.73) | 182 (23.63) | 1.31 (0.82-2.09) | 1.66 (0.81-3.41) |
| 6-12 months | 16 (8.29) | 70 (9.09) | 1.27 (0.67-2.43) | 2.43 (0.84-7.00) |
| 13-24 months | 20 (10.36) | 82 (10.65) | 1.21 (0.66-2.22) | 1.62 (0.64-4.13) |
| 25+ months | 67 (34.71) | 260 (33.77) | 1.12 (0.72-1.73) | 1.55 (0.75-3.18) |
| **Cardiovascular -** | - | - | - | - |
| No antidepressant | 685 (23.63) | 2,712 (23.55) | Reference | Reference |
| 1-6 months | 674 (23.25) | 2,481 (21.54) | 0.93 (0.82-1.05) | 0.92 (0.81-1.06) |
| 6-12 months | 275 (9.49) | 1,000 (8.68) | 0.91 (0.78-1.07) | 0.90 (0.76-1.07) |
| 13-24 months | 274 (9.45) | 1,175 (10.20) | 1.08 (0.92-1.27) | 1.04 (0.87-1.23) |
| 25+ months | 991 (34.18) | 4,148 (36.03) | 1.06 (0.95-1.19) | 1.06 (0.93-1.22) |
| **Cancer -** | - | - | - | - |
| No antidepressant | 923 (21.16) | 3,937 (22.70) | Reference | Reference |
| 1-6 months | 1,340 (30.71) | 3,657 (21.08) | 0.63 (0.57-0.70) | 0.62 (0.55-0.71) |
| 6-12 months | 466 (10.68) | 1,560 (8.99) | 0.77 (0.68-0.88) | 0.84 (0.71-1.00) |
| 13-24 months | 451 (10.34) | 1,904 (10.98) | 0.98 (0.86-1.12) | 1.03 (0.87-1.22) |
| 25+ months | 1,183 (27.11) | 6,288 (36.25) | 1.25 (1.13-1.38) | 1.14 (0.99-1.31) |
| **Respiratory -** | - | - | - | - |
| No antidepressant | 307 (16.53) | 1,600 (21.71) | Reference | Reference |
| 1-6 months | 421 (22.67) | 1,559 (21.15) | 0.70 (0.59-0.82) | 0.72 (0.59-0.87) |
| 6-12 months | 167 (8.99) | 714 (9.69) | 0.80 (0.65-0.99) | 0.81 (0.63-1.04) |
| 13-24 months | 238 (12.82) | 775 (10.51) | 0.61 (0.51-0.74) | 0.57 (0.45-0.72) |
| 25+ months | 724 (38.99) | 2,723 (36.94) | 0.71 (0.61-0.82) | 0.78 (0.64-0.95) |
| **All unnatural -** | - | - | - | - |
| No antidepressant | 39 (12.79) | 259 (21.28) | Reference | Reference |
| 1-6 months | 74 (24.26) | 291 (23.91) | 0.56 (0.36-0.87) | 0.54 (0.34-0.85) |
| 6-12 months | 35 (11.48) | 108 (8.88) | 0.42 (0.25-0.72) | 0.34 (0.19-0.62) |
| 13-24 months | 45 (14.75) | 128 (10.52) | 0.40 (0.25-0.66) | 0.41 (0.24-0.70) |
| 25+ months | 112 (36.72) | 431 (35.41) | 0.55 (0.37-0.83) | 0.50 (0.31-0.80) |
| **All cause -** | - | - | - | - |
| 0 | 2,655 (20.63) | 11,642 (22.82) | Reference | Reference |
| 1 | 5,643 (43.85) | 22,486 (44.08) | 1.11 (1.06-1.18) | 1.15 (1.09-1.22) |
| 2 | 2,733 (21.24) | 9,763 (19.14) | 1.25 (1.17-1.33) | 1.24 (1.15-1.32) |
| 3+ | 1,838 (14.28) | 7,118 (13.96) | 1.15 (1.07-1.23) | 1.17 (1.09-1.26) |
| **Endocrine -** | - | - | - | - |
| 0 | 50 (25.91) | 176 (22.86) | Reference | Reference |
| 1 | 71 (36.79) | 356 (46.23) | 1.45 (0.95-2.21) | 1.68 (0.89-3.17) |
| 2 | 41 (21.24) | 123 (15.97) | 0.85 (0.52-1.39) | 1.51 (0.67-3.41) |
| 3+ | 31 (16.06) | 115 (14.94) | 1.07 (0.64-1.79) | 1.82 (0.79-4.23) |
| **Cardiovascular -** | - | - | - | - |
| 0 | 685 (23.63) | 2,712 (23.55) | Reference | Reference |
| 1 | 1,227 (42.32) | 5,113 (44.40) | 1.05 (0.95-1.17) | 1.00 (0.89-1.13) |
| 2 | 583 (20.11) | 2,117 (18.38) | 0.91 (0.80-1.04) | 0.91 (0.78-1.05) |
| 3+ | 404 (13.94) | 1,574 (13.67) | 0.98 (0.85-1.13) | 1.02 (0.87-1.20) |
| **Cancer -** | - | - | - | - |
| 0 | 923 (21.16) | 3,937 (22.70) | Reference | Reference |
| 1 | 2,056 (47.12) | 7,755 (44.71) | 0.88 (0.80-0.96) | 0.82 (0.72-0.92) |
| 2 | 883 (20.24) | 3,353 (19.33) | 0.88 (0.79-0.98) | 0.86 (0.74-0.99) |
| 3+ | 501 (11.48) | 2,301 (13.26) | 1.07 (0.94-1.21) | 0.89 (0.76-1.06) |
| **Respiratory -** | - | - | - | - |
| 0 | 307 (16.53) | 1,600 (21.71) | Reference | Reference |
| 1 | 813 (43.78) | 3,284 (44.55) | 0.76 (0.65-0.88) | 0.75 (0.63-0.90) |
| 2 | 427 (23.00) | 1,437 (19.50) | 0.63 (0.53-0.74) | 0.68 (0.56-0.84) |
| 3+ | 310 (16.69) | 1,050 (14.24) | 0.63 (0.53-0.75) | 0.66 (0.53-0.83) |
| **All unnatural -** | - | - | - | - |
| 0 | 39 (12.79) | 259 (21.28) | Reference | Reference |
| 1 | 131 (42.95) | 571 (46.92) | 0.62 (0.42-0.93) | 0.59 (0.38-0.90) |
| 2 | 85 (27.87) | 255 (20.95) | 0.43 (0.28-0.66) | 0.36 (0.22-0.58) |
| 3+ | 50 (16.39) | 132 (10.85) | 0.37 (0.23-0.61) | 0.31 (0.18-0.54) |

For our cause-specific mortality outcomes, we only observed an elevated adjusted IRR in the subgroup with endocrine causes of death, although the confidence interval crossed the null value of 1 (adjusted IRR 1.67, 95% CI 0.92-3.04). The majority of these deaths had diabetes mellitus recorded as the cause. We observed reduced rates of mortality for other cause-specific subgroups, with the lowest adjusted IRR in the subgroup with unnatural causes of death (IRR 0.48, 95% CI 0.32-0.72), followed by respiratory (IRR 0.72, 95% CI 0.61-0.86), and cancer (IRR 0.83, 95% CI 0.75-0.93). We did not observe evidence of a difference in rates of mortality caused by cardiovascular disease (IRR 0.98, 95% CI 0.88-1.10).

The rate of all-cause and cause-specific mortality did not significantly differ according to the cumulative duration of the antidepressant treatment or according to the number of antidepressant agents prescribed (Table 3).

## DISCUSSION

### Summary of findings

We found that older adults with depression who were prescribed any antidepressant at least once had higher rates of all-cause mortality compared to those who were diagnosed with depression but were not prescribed an antidepressant. The only cause of mortality with increased rates was endocrine, however, this was not statistically significant. We found no association between antidepressant prescribing and cardiovascular mortality and reduced rates of mortality associated with antidepressant prescribing for cancer, respiratory, and unnatural causes. This suggests that there may be specific causes of death which were not included in our analysis that account for the overall increase in all-cause mortality. We did not observe differential effects by cumulative duration of antidepressant prescribing or the number of antidepressants prescribed.

### Limitations

While prescriptions issued in English primary care are automatically recorded, meaning that our exposure variable (antidepressant prescribing) was complete and accurate, we were unable to account for adherence to antidepressant treatment. Therefore, we cannot be certain that our findings were causal effects of antidepressant medication, and may alternatively represent differences in people who were prescribed versus not prescribed treatment. Depression severity is not routinely recorded in primary care, which is often an indication for treatment, therefore our findings may have been subject to confounding by indication. However, we found reduced rates of mortality in a range of causes, which is the opposite direction of effect to that which would be expected, if confounding by indication had been present.

We adjusted for a wide variety of potential confounding variables that were measured in the data, including basic demographics, comorbidities, and medication history. However, all confounders were measured at baseline and the median duration of observation for all participants was 8.18 years. Therefore, older adults who were prescribed an antidepressant medication could have potentially seen an improvement or decline in physical or mental health during this time, which may have introduced time-varying confounding. In addition, we were unable to adjust for potential confounders which were not available from the EHR dataset, for example socio-economic status, life events, lifestyle choices, and social and environmental factors. As such, as with any observational research, there may have been some residual unmeasured confounding.

### Explanation for findings and comparison with literature

For all-cause mortality, our finding was in line with the findings of Coupland et al.^9^ This was the opposite of what we hypothesised, that antidepressant prescribing would improve physical health by improving mental health, thus prompting a reduction in mortality rates. However, we saw different effects according to the specific cause of mortality, and it is likely that the all-cause result was driven by and other specific causes of death which were not included in this study. We focused on the most common somatic causes of death and unnatural causes, but did not include dementia which is the leading cause of death in England and Wales.^18^ Antidepressant prescribing is particularly common in older adults with dementia and antidepressants may be started around the time of dementia diagnosis.^19^ Therefore, we suspect the increased risk of all-cause mortality that we observed is reflective the association between dementia and antidepressant use, rather than a causal effect of antidepressants themselves. .

Our finding of reduced risk of mortality from respiratory, cancer and unnatural causes associated with antidepressant prescribing is inline with our hypothesis. ^2014^A conceivable explanation for the association we observed between antidepressant prescribing and reduced rates of unnatural mortality, is that the antidepressant treatment is successfully treating depression, thus improving mental health and reducing suicidal ideation. This is in line with previous research in older adults.^11^. However, it should be noted that unnatural mortality does not primarily refer to suicide, but also mortality attributable to falls and other accidents, for example. Though it is possible that a considerable number of suicides may be misclassified as accidental deaths,^21^ as depression is associated with increased frailty,^4^ which in turn is associated with mortality from accidents and injury,^22^ the successful treatment of depression may help to prevent these deaths. Depression is also associated with increased risk of respiratory diseases^23^ and cancer.^24^ Therefore, the reduced rates of mortality observed for cancer and respiratory causes of mortality may be explained by the antidepressant treatment successfully treating depression, which in turn improves physical health. We similarly expected to see reduced rates of cardiovascular and endocrine mortality, due to the improvement of mental health leading to an improvement in cardiovascular health. However, some antidepressants are known to cause cardiac and metabolic side effects,^7^ and so this may have cancelled out the beneficial effects of reducing depression symptoms on cardiovascular and metabolic health. We do not consider our findings to be sufficient to support this explanation. Further research, using causal methods, is required to investigate effects different antidepressant classes, with different side effect profiles.

We observed that all-cause and cause-specific mortality rates did not change depending on the cumulative duration of the antidepressant prescription. This was in line with our hypothesis, that there would be no dose response relationship between antidepressant treatment and mortality. We also did not find an association between the number of antidepressant agents prescribed and mortality. We had hypothesised that an increased number of antidepressant agents would represent treatment resistant depression, and so the protective effect against mortality would be nullified. This did not appear to be the case. However, it is possible that people in the study were being successfully treated with one or more antidepressants.

### Implications

We found that the association between antidepressant prescribing and mortality varies considerably by cause. We demonstrated reduced rates of mortality associated with antidepressant prescribing within the cancer, respiratory, and unnatural (including suicide) causes of death. This suggests that treating depression with antidepressants could be protective against mortality from these causes. Clinicians should be aware of the potential benefits of antidepressant treatment to physical health in older adults, so that the identification and treatment of depression is prioritised. Further research is required to understand the increase we observed in all-cause mortality when older adults with depression were prescribed antidepressants, and the null findings for cardiovascular and endocrine causes of mortality. Given this, care should still be taken when making prescribing decisions.

## Data Availability

Data are available following application from CPRD.

## ADDITIONAL INFORMATION

### Funding

No funding was received directly for this study.

AJ acknowledged funding obtained from UK Research and Innovation funding for the Population Mental Health consortium (grant no MR/Y030788/1) which is part of Population Health Improvement UK (PHI-UK), a national research network which works to transform health and reduce inequalities through change at the population level. AJ acknowledges funding obtained from UKRI Mental Health Platform [MR/Z000548/1] and MRC Grant Offer [UKRI3108]. JH and DO acknowledge funding from HDR UK DATAMIND hub, which is funded by the UK Research and Innovation (UKRI) [MR/W014386/1]. JH acknowledges funding from UKRI grant MR/V023373/1. JH and DO are supported by the University College London Hospitals NIHR Biomedical Research Centre and the NIHR North Thames Applied Research Collaboration. AW has no funding to disclose.

The funders as above had no role in study design, data collection, data analysis, data interpretation or writing of the report. The views expressed in this article are those of the authors and not necessarily those of any of the above funders.

### Ethical approval

The authors assert that all procedures contributing to this work comply with the ethical standards of the relevant national and institutional committees and with the Declaration of Helsinki. CPRD has overarching ethical approval from the NHS Health Research Authority Research Ethics Committee for the collection and release of anonymised patient data for observational research (REC reference: 05/MRE04/87). The study protocol was approved by CPRD’s Independent Scientific Advisory Committee (protocol number: 21_001648). As the study used anonymised patient data, individual patient consent was not required.

### Competing interests

JH has received consultancy fees from juli Health and the Wellcome Trust. He is a co-founder and shareholder of juli Health. juli Health has a patent pending. JH is a member of the British Journal of Psychiatry Editorial Board, but did not take part in the review or decision-making process of this paper. No other authors report declarations of interest.

## Acknowledgements

None

