## Supplementary Files for "The association between antidepressant prescribing and mortality in older adults in English primary care"

**SUPPLEMENTARY MATERIAL**

**Supplementary File A – Antidepressants included as exposures**

SSRI’s (citalopram, escitalopram, fluoxetine, fluvoxamine, paroxetine, sertraline), SNRI’s (duloxetine, venlafaxine), TCA’s (amitriptyline, amoxapine, clomipramine, dosulepin, oral doxepin, imipramine, lofepramine, maprotiline, nortriptyline, trimipramine), MAOI’s (isocarboxazid, phenelzine, tranylcypromine), and atypical (Agomelatine, mianserin, mirtazapine, moclobemide, nefazodone, reboxetine, trazodone, tryptophan, vortioxetine). As recommended for depression the TCA’s amitriptyline and nortriptyline were included only at the antidepressant dose of >=50mg per day, rather than lower hypnotic or neuralgia doses.

**Supplementary File B – Confounders**

The demographic characteristics used for matching (sex and GP practice) were adjusted for, as well as ethnicity. Age was not adjusted for as all participants were 65 years old at study entry. Ethnicity was recorded as “White” if information regarding ethnicity was missing. Reasoning for this is that the CPRD population has been found to be representative of the UK population in terms of ethnicity (Shiekh et al., 2023; CPRD, 2022). Furthermore, 93% or more individuals with missing ethnicity would be expected to be of white ethnicity; this approach is in line with other research studies utilising the CPRD dataset (Hippisley-Cox et al., 2008).

The health characteristics comorbidities, smoking status, and medication history were also adjusted for during analysis, as it was conceivable that these may be confounders through association with antidepressant use (either directly or indirectly through an association with depression) and mortality (either directly or indirectly through an association with poor overall physical health, or health behaviours). Based on the codes from the Elixhauser comorbidity list (Elixhauser et al., 1998) the following comorbidities (as individual comorbidities) were included: alcohol abuse, blood loss anaemia, cardiac arrhythmia, chronic pulmonary disease, coagulopathy, congestive heart failure, deficiency anaemia, drug abuse, fluid and electrolyte disorders, human immunodeficiency virus (HIV) and human immunodeficiency virus infection and acquired immune deficiency syndrome (AIDS), hypertension (uncomplicated), hypertension (with end-organ damage), hypothyroidism, liver disease, lymphoma, metastatic cancer, obesity, other neurological disorders, paralysis, peptic ulcer disease, peripheral vascular disease, psychoses, pulmonary circulation disorders, renal disease, rheumatoid arthritis and collagen disease, solid tumour or leukaemia, valvular disease, weight loss, diabetes (uncomplicated), and diabetes (with end-organ damage).

Individuals were categorised as “current smoker” (the most recent smoking code, related to current smoking within 12 months before study entry), “ex-smoker” (most recent smoking code related to historic smoking, or most recent code related to current smoking more than 12 months before study entry, or most recent code related to non-smoking with prior codes related to current or historic smoking), or “non-smoker” (non-smoking codes only or no codes relating to smoking).

Medication history was defined as the number of different medications prescribed to an individual (excluding vaccinations, topical medications, and supplements) during the 90 days leading up to the study entry.

At study entry, it was impossible to account for markers of depression and depression severity, therefore, to indicate previous depression at a severity requiring pharmacological treatment, any previous antidepressant prescription in the 12 months prior to the study entry were included.

**Supplementary File C - Details on the breakdown of different causes of death. The number and percentage of older adults who died of different types of cancer, cardiovascular diseases, endocrine conditions, respiratory diseases, and unnatural causes.**

**Table 1:** *The different types of cancers which caused death in older adults who had an antidepressant prescription and those without an antidepressant prescription.*

| **Type of cancer** | **Total (%)** | **Not prescribed antidepressant (%)** | **Prescribed antidepressant (%)** |
| --- | --- | --- | --- |
| **Total cases and controls** | 21,709 (100) | 4,860 (22.4) | 16,849 (77.6) |
| **All cancer deaths** | 4,363 (100) | 923 (21.2) | 3,440 (78.8) |
| **Lip, oral or pharynx** | 47 (100) | 25 (53.2) | 22 (46.8) |
| **Digestive organs** | 996 (100) | 483 (48.5) | 513 (51.5) |
| **Respiratory and intrathoracic organs** | 1,005 (100) | 446 (44.4) | 559 (55.6) |
| **Bone and articular cartilage** | 7 (100) | 3 (42.9) | 4 (57.1) |
| **Skin** | 57 (100) | 27 (47.4) | 30 (52.6) |
| **Mesothelial and soft tissue** | 90 (100) | 36 (40) | 54 (60) |
| **Breast** | 273 (100) | 121 (44.3) | 152 (55.7) |
| **Female genital organs** | 219 (100) | 97 (44.3) | 122 (55.7) |
| **Male genital organs** | 208 (100) | 102 (49) | 106 (51) |
| **Urinary tract** | 162 (100) | 62 (38.3) | 100 (61.7) |
| **Eye, brain and other parts of central nervous system** | 99 (100) | 58 (58.6) | 41 (41.4) |
| **Thyroid and other endocrine glands** | 7 (100) | 4 (57.1) | 3 (42.9) |
| **Lymphoid, haematopoietic and related tissue** | 303 (100) | 147 (48.5) | 156 (51.5) |
| **Multiple sites** | 11 (100) | 5 (45.5) | 6 (54.5) |
| **Benign neoplasm** | 8 (100) | 6 (75) | 2 (25) |
| **Unknown, other or unspecified** | 13,854 (100) | 2,315 (16.7) | 11,539 (83.3) |

**Table 2:** *The different types of cardiovascular causes of death in older adults who had an antidepressant prescription and those without an antidepressant prescription.*

| **Type of cardiovascular disease** | **Total** | **Not prescribed antidepressant** | **Prescribed antidepressant** |
| --- | --- | --- | --- |
| **Total cases and controls** | 14,415 (100) | 3,397 (23.6) | 11,018 (76.4) |
| **All cardiovascular deaths** | 2,899 (100) | 685 (23.6) | 2,214 (76.4) |
| **Chronic rheumatic heart diseases** | 18 (100) | 8 (44.4) | 10 (55.6) |
| **Hypertensive diseases** | 80 (100) | 34 (42.5) | 46 (57.5) |
| **Ischaemic heart diseases** | 1,326 (100) | 670 (50.5) | 656 (49.5) |
| **Pulmonary heart disease and diseases of pulmonary circulation** | 68 (100) | 28 (41.2) | 40 (58.8) |
| **Other forms of heart disease** | 282 (100) | 135 (47.9) | 147 (52.1) |
| **Cerebrovascular diseases** | 553 (100) | 237 (42.9) | 316 (57.1) |
| **Diseases of arteries, arterioles and capillaries** | 168 (100) | 69 (41.1) | 99 (58.9) |
| **Diseases of veins, lymphatic vessels and lymph nodes, not elsewhere classified** | 46 (100) | 36 (78.3) | 10 (21.7) |
| **Unknown, other and unspecified** | 8,975 (100) | 1,495 (16.7) | 7,480 (83.3) |

**Table 3:** *The different types of endocrine causes of death in older adults who had an antidepressant prescription and those without an antidepressant prescription.*

| **Type of endocrine condition** | **Total** | **Not prescribed antidepressant** | **Prescribed antidepressant** |
| --- | --- | --- | --- |
| **Total cases and controls** | 963 (100) | 226 (23.5) | 737 (76.5) |
| **All endocrine deaths** | 193 (100) | 50 (25.9) | 143 (74.1) |
| **Diabetes mellitus** | 132 (100) | 54 (40.9) | 78 (59.1) |
| **Other disorders of glucose regulation and pancreatic internal secretion** | 1 (100) | 1 (100) | 0 (0) |
| **Disorders of other endocrine glands** | 3 (100) | 1 (33.3) | 2 (66.7) |
| **Malnutrition** | 1 (100) | 0 (0) | 1 (100) |
| **Obesity and other hyperalimentation** | 11 (100) | 3 (27.3) | 8 (72.7) |
| **Metabolic disorders** | 26 (100) | 13 (50) | 13 (50) |
| **Unknown or unspecified** | 596 (100) | 104 (17.4) | 492 (82.6) |

**Table 4:** *The different types of respiratory causes of death in older adults who had an antidepressant prescription and those without an antidepressant prescription.*

| **Type of respiratory disease** | **Total** | **Not prescribed antidepressant** | **Prescribed antidepressant** |
| --- | --- | --- | --- |
| **Total cases and controls** | 9,228 (100) | 1,907 (20.7) | 7,321 (79.3) |
| **All respiratory deaths** | 1,857 (100) | 307 (16.5) | 1,550 (83.5) |
| **Influenza and pneumonia** | 313 (100) | 126 (40.3) | 187 (59.7) |
| **Other acute lower respiratory infections** | 20 (100) | 5 (25) | 15 (75) |
| **Chronic lower respiratory diseases** | 1,055 (100) | 414 (39.2) | 641 (60.8) |
| **Lung diseases due to external agents** | 39 (100) | 14 (35.9) | 25 (64.1) |
| **Other respiratory diseases principally affecting the interstitium** | 164 (100) | 74 (45.1) | 90 (54.9) |
| **Suppurative and necrotic conditions of lower respiratory tract** | 7 (100) | 5 (71.4) | 2 (28.6) |
| **Other diseases of pleura** | 8 (100) | 5 (62.5) | 3 (37.5) |
| **Unknown or unspecified** | 5,765 (100) | 957 (16.6) | 4,808 (83.4) |

**Table 5:** *The different types of unnatural causes of death in older adults who had an antidepressant prescription and those without an antidepressant prescription.*

| **Type of unnatural death** | **Total** | **Not prescribed antidepressant** | **Prescribed antidepressant** |
| --- | --- | --- | --- |
| **Total cases and controls** | 1,522 (100) | 298 (19.6) | 1,224 (80.4) |
| **All unnatural deaths** | 305 (100) | 39 (12.8) | 266 (87.2) |
| **Falls** | 59 (100) | 19 (32.2) | 40 (67.8) |
| **Accidental poisoning** | 19 (100) | 7 (36.8) | 12 (63.2) |
| **Other accidents** | 49 (100) | 25 (51) | 24 (49) |
| **Intentional self harm** | 111 (100) | 31 (27.9) | 80 (72.1) |
| **Complications of medical and surgical care** | 22 (100) | 9 (40.9) | 13 (59.1) |
| **Unknown or unspecified** | 957 (100) | 168 (17.6) | 789 (82.4) |
